# LATENT-RCT: Foundation-Model Representations of the Electronic Health Record and Electrocardiogram in Target Trial Emulation

**DOI:** 10.64898/2026.12.11.26370234

**Authors:** Ryan B. Choi, Bruno Batinica, Lovedeep S. Dhingra, Akshay Khunte, Matthew Chen, Aline Pedroso, Evangelos K. Oikonomou, Rohan Khera

## Abstract

Randomized controlled trials (RCTs) remain the gold standard for evaluating medical interventions, yet their cost and limited representativeness have increased reliance on target trial emulations in routine-care data, in which confounding control is limited to the covariates that investigators can measure and code. This study explores how foundation-model representations of the electronic health record (AI-EHR) and of the electrocardiogram (AI-ECG) can strengthen confounding control in trial emulations. Using EHR data linked to routine 12-lead ECGs from a large US health system, we emulated 31 cardiovascular RCTs (211,054 patient-trial records) and showed that adding AI-ECG to conventional propensity scores improved balance on held-out characteristics, most strongly for echocardiographic measures of cardiac structure and function that no propensity score included. Demographics and AI-EHR yielded similar balance to a high-dimensional propensity score built from the same coded record, and combining both representations with demographics reduced held-out imbalance by 8.0% relative to the high-dimensional score. Adding both representations to the five-diagnosis score reduced the mean absolute difference between emulated and published RCT log hazard ratios by 31%. AI-ECG also improved balance in MIMIC-IV, with a similar pattern in the Cardiovascular Health Study. In a separate experiment, we sampled participants from SPRINT’s randomized arms to create a biomarker imbalance. Adding AI-ECG recovered 11% to 32% of the change in the treatment-effect estimate achieved by adjusting for the biomarker directly. These results highlight the potential of foundation-model representations to provide scalable, reusable confounding control for trial emulations across health systems.

## INTRODUCTION

Randomization is the gold standard for establishing causal inference. In randomized clinical studies, interventions are assigned by chance, which balances measured and unmeasured baseline characteristics across treatment groups on average. Differences in outcomes can then be attributed to the intervention itself.^1^ Randomized controlled trials (RCTs) are, however, expensive and time-consuming. They are also often infeasible or unrepresentative for important populations, such as older, multimorbid or underrepresented patients who receive these therapies in practice.^2^

Inferring causal effects from the data already generated in routine care therefore remains an unmet need. In target trial emulation, investigators specify the protocol of a hypothetical RCT and emulate it using observational data.^3^ Confounding is traditionally addressed with propensity scores (PS) estimated from structured variables chosen by investigators. This strategy balances measured characteristics well, and benchmarking against completed RCTs has shown that well-designed emulations can reproduce trial results.^4,5^ Its ability to address confounding depends on which characteristics are measured and included. Most emulations rely on claims data, which record diagnoses, procedures and prescriptions consistently.^6^ Electronic health records (EHRs) capture clinical measurements at the point of care and are available within individual health systems, making them actionable for site-specific evidence generation.^7^ However, laboratory values, vital signs and imaging are missing for many patients, and not at random. These measurements therefore cannot be relied on for adjustment.^8^

This gap is particularly consequential in cardiovascular medicine. Many determinants of both treatment choice and prognosis are physiological: ventricular function, chamber size, atrial substrate, congestion and conduction. These are the characteristics most likely to confound comparisons and least likely to be captured in structured data. The 12-lead electrocardiogram (ECG) offers a potential solution. It is inexpensive and acquired routinely across the health system.^9^ Artificial intelligence applied to the ECG (AI-ECG) detects left ventricular dysfunction, structural heart disease and other latent phenotypes.^9–12^ Foundation-model embeddings compress this information into general-purpose representations of cardiac physiology.^13^ Because the ECG records current cardiac physiology and is available for most patients, AI-ECG representations may capture confounding that structured data miss and partly compensate for physiological measurements that are missing from routine-care data.

The structured data themselves pose a second challenge. Conventional PS covariates, from a short list of diagnoses to the hundreds of code features selected by high-dimensional PS algorithms,^14^ must be specified, coded and validated for each study, and coding practices differ across health systems.

Foundation models of the EHR offer an alternative. These models are pretrained on sequences of diagnosis, medication, procedure, measurement and visit codes from millions of patients, and summarize each patient’s coded history, including the order of events, in a general-purpose representation (AI-EHR) that requires no study-specific feature engineering.^15,16^ The two representations differ in what they can see. The ECG records current cardiac physiology that is rarely coded, whereas the EHR representation reflects which conditions were diagnosed and which tests and treatments were ordered, but not their measured values. Whether either representation, alone or together, improves confounding control and better replicates the results of known cardiovascular trials is not known.

Here, we designed Learned Adjustment for Target-trial Emulation with Non-traditional Traits, benchmarked against RCTs (LATENT-RCT), in which we evaluated whether AI-EHR and AI-ECG representations improve confounding control in 31 emulations of cardiovascular RCTs in a large health system, with external validation in a second health system and in an epidemiological cohort study. We assessed (i) balance on held-out clinical, laboratory and echocardiographic characteristics when each representation was added to conventional PS specifications, (ii) whether the two foundation-model representations improved balance compared with PS built from investigator-chosen covariates, (iii) agreement with RCT results, and (iv) bias removal when confounding was introduced inside a randomized trial.

## METHODS

### Data sources

We used EHR data from the Yale New Haven Health System (YNHHS), a large academic health system with 5 hospitals and large community practices. We mapped the structured EHR data to the Observational Medical Outcomes Partnership (OMOP) common data model and linked them to structured echocardiography reports and raw 12-lead ECG signals. State vital statistics records supplemented EHR-based ascertainment of death (eMethods 1). We included patients with index dates from 2011 through 2024 (eTable 1). The Yale Institutional Review Board approved the study and waived informed consent for this secondary analysis of existing data.

For external validation, we used two further data sources. First, we used deidentified data from Beth Israel Deaconess Medical Center. Medical data included electronic health records from admitted patients (MIMIC-IV, version 3.1) and 12-lead ECGs (MIMIC-IV-ECG, version 1.0).^17,18^ Second, we used the Cardiovascular Health Study (CHS), a community cohort of adults aged 65 years or older with annual clinic visits, medication inventories, echocardiography, laboratory measures and adjudicated cardiovascular events.^19^ For a separate experiment on biomarker-related confounding, we used baseline ECGs and outcome data from SPRINT.^20^

### Trial selection and target trial specification

Trials were selected with two sets of criteria (eMethods 3). Feasibility criteria required that a trial could be emulated in the EHR, with an identifiable intervention and comparator, an ascertainable primary endpoint and a sufficient number of patients with an ECG and of outcome events. Emulation-quality criteria then graded, from design information alone, how closely each emulation could reproduce its trial’s design, comparator and outcome, as excellent, good, moderate or limited, and limited emulations were excluded.^5^ Of 99 candidate cardiovascular RCTs screened in YNHHS, 37 met the feasibility criteria and 31 were analyzed (3 excellent, 11 good and 17 moderate emulations) (Table 1; eFigure 1).

**Figure 1.**
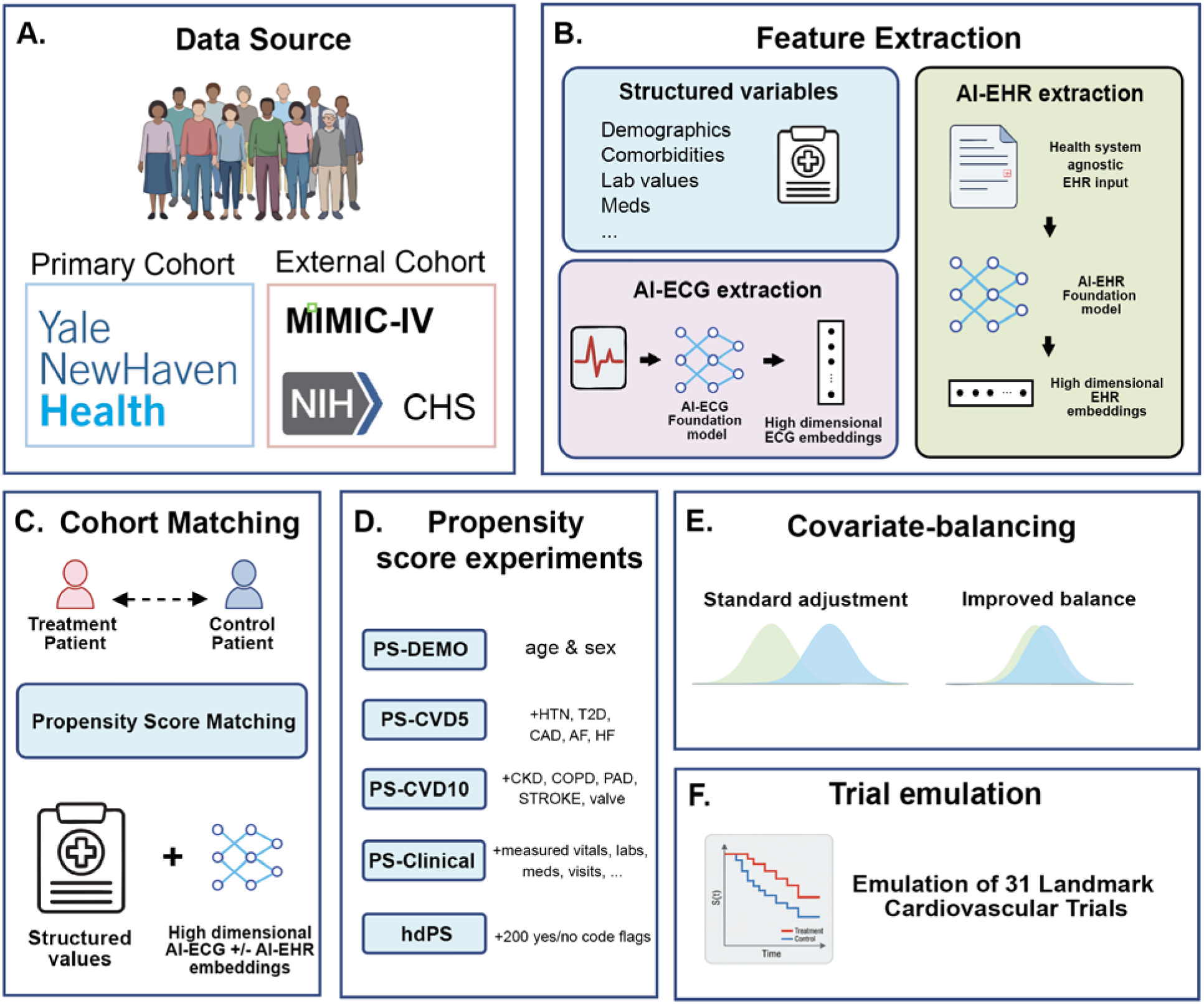
Study overview. **A.** The primary cohort (Yale New Haven Health System) and the external cohorts (MIMIC-IV and the Cardiovascular Health Study, accessed through the NIH). **B.** Feature extraction included structured variables (demographics, comorbidities, laboratory values and medications); AI-ECG extraction, in which an ECG foundation model converts the 12-lead ECG into high-dimensional ECG embeddings; and AI-EHR extraction, in which an EHR foundation model converts a health-system-agnostic coded EHR input into high-dimensional EHR embeddings. **C. Treatment** and control patients were matched by propensity score, using structured values with high-dimensional AI-ECG and/or AI-EHR embeddings. **D.** Propensity score experiments included five specifications of increasing richness (PS-Demo, PS-CVD5, PS-CVD10, PS-Clinical and hdPS), each fitted with and without the embeddings. **E.** Covariate balancing on held-out characteristics after standard adjustment and with the embeddings added. **F.** Trial emulation of 31 landmark cardiovascular trials and comparison of the emulated hazard ratios with the RCT results.

**Table 1.** Target trials emulated in the Yale New Haven Health System. Population, intervention, comparator, outcome and time (PICOT) elements, RCT result and emulation quality for the 37 trials that met the feasibility criteria. RCT estimates are hazard ratios with 95% CIs unless indicated in brackets (RR, relative risk; other interval levels as published); ROCKET-AF is the intention-to-treat estimate. Time is the trial-matched follow-up horizon. Placebo proxy marks placebo-controlled trials emulated with an active comparator. Emulation quality is the adjudicated four-tier rating from design information, with total design points in parentheses (eMethods 3); limited emulations were excluded from the analyzed set. Cardiac-physiology decision is the descriptive grouping used in eFigure 3 (rhythm control; heart-failure and renin–angiotensin drug choice); the blinded physiologic labels are in eTable 7. The emulated outcome omitted components that could not be ascertained from EHR data in LODESTAR and PROVE IT-TIMI 22 (coronary revascularization), AMPLIFY (VTE-related death), FRAIL-AF (clinically relevant non-major bleeding) and CABANA (disabling stroke) (eTable 1). *Abbreviations:* ACEi, angiotensin-converting enzyme inhibitor; ACS, acute coronary syndrome; AF, atrial fibrillation; APTC, Antiplatelet Trialists’ Collaboration; ARB, angiotensin receptor blocker; CHD, coronary heart disease; CI, confidence interval; CNS, central nervous system; CV, cardiovascular; CVD, cardiovascular disease; DOAC, direct oral anticoagulant; DPP-4i, dipeptidyl peptidase-4 inhibitor; ECG-LVH, electrocardiographic left ventricular hypertrophy; HF, heart failure; HR, hazard ratio; LAA, left atrial appendage; MACE, major adverse cardiovascular events; MI, myocardial infarction; RR, relative risk; SGLT2i, sodium-glucose cotransporter-2 inhibitor; T2D, type 2 diabetes; UA, unstable angina; VTE, venous thromboembolism.

| **Area** | **Trial** | **Population** | **Intervention** | **Comparator** | **Outcome (RCT primary endpoint)** | **Time (mo)** | **RCT estimate (CI)** | **Emulation quality (points)** | **Analyzed (31)** | **Cardiac-physiology decision** |
|---|---|---|---|---|---|---|---|---|---|---|
| AF | ARISTOTLE | AF | apixaban | warfarin | stroke or systemic embolism | 22 | 0.79 (0.66–0.95) | Excellent (0) | Yes | No |
| AF | ROCKET-AF | AF | rivaroxaban | warfarin | stroke or systemic embolism | 23 | 0.88 (0.74–1.03) | Excellent (0) | Yes | No |
| AF | RE-LY | AF | dabigatran | warfarin | stroke or systemic embolism | 24 | 0.66 (0.53–0.82) [RR] | Excellent (0) | Yes | No |
| AF | EAST-AFNET 4 | Early AF (diagnosis ≤1 y) on rate control | rhythm-control drug added | continued rate control | CV death, stroke, HF or ACS hospitalization | 61 | 0.79 (0.66–0.94) [96% CI] | Moderate (3) | Yes | Yes |
| AF | CABANA | AF | catheter ablation | antiarrhythmic drug | death, disabling stroke, serious bleeding or cardiac arrest | 49 | 0.86 (0.65–1.15) | Moderate (3) | Yes | Yes |
| AF | AFFIRM | AF on rate control, age ≥65 | rhythm-control drug added | continued rate control | all-cause death | 42 | 1.15 (0.99–1.34) | Good (1) | Yes | Yes |
| AF | AF-CHF | AF with HF on rate control | rhythm-control drug added | continued rate control | CV death | 37 | 1.06 (0.86–1.30) | Good (2) | Yes | Yes |
| AF | FRAIL-AF | AF on warfarin, age ≥75 | switch to DOAC | warfarin | major or clinically relevant non-major bleeding | 12 | 1.69 (1.23–2.32) [cause-specific HR] | Moderate (2) | Yes | No |
| AF | LAAOS III | AF undergoing cardiac surgery | surgical LAA occlusion | surgery without LAA occlusion | ischemic stroke or systemic embolism | 46 | 0.67 (0.53–0.85) | Good (2) | Yes | No |
| AF | RAFT-AF | AF with HF on rate control | catheter ablation | continued rate control | all-cause death or HF event | 36 | 0.71 (0.49–1.03) | Good (2) | Yes | Yes |
| AF | ACTIVE W | AF with ≥1 stroke risk factor, age ≥55 | clopidogrel | warfarin | stroke, non-CNS systemic embolism, MI or vascular death | 15 | 1.44 (1.18–1.76) [RR] | Moderate (3) | Yes | No |
| HF | COMET | HF | carvedilol | metoprolol | all-cause mortality | 58 | 0.83 (0.74–0.93) | Good (1) | Yes | Yes |
| HF | PARADIGM-HF | HF on ACEi/ARB (switch at time zero) | sacubitril-valsartan | ACEi | CV death or first HF hospitalization | 27 | 0.80 (0.73–0.87) | Moderate (3) | Yes | Yes |
| HF | TRANSFORM-HF | HF hospitalization (discharge within 30 d) | torsemide | furosemide | all-cause mortality | 12 | 1.02 (0.89–1.18) | Moderate (2) | Yes | Yes |
| HF | ELITE II | HF, age ≥60 | ARB | ACEi | all-cause mortality | 18 | 1.13 (0.95–1.35) [95.7% CI] | Good (1) | Yes | Yes |
| HF | EMPEROR-Preserved | HF with T2D | SGLT2i | DPP-4i (placebo proxy) | CV death or HF hospitalization | 26 | 0.79 (0.69–0.90) | Moderate (3) | Yes | Yes |
| Hypertension | LIFE | Hypertension with ECG-LVH, age 55–80 | ARB | β-blocker | CV death, MI or stroke | 58 | 0.87 (0.77–0.98) | Moderate (3) | Yes | No |
| Hypertension | ALLHAT | Hypertension, age ≥55 | amlodipine | thiazide | fatal CHD or nonfatal MI | 59 | 0.98 (0.90–1.07) [RR] | Limited (4) | No: limited | No |
| Hypertension | VALUE | Hypertension, age ≥50 | ARB | amlodipine | cardiac morbidity and mortality composite | 50 | 1.04 (0.94–1.15) | Limited (4) | No: limited | No |
| Hypertension | ASCOT-BPLA | Hypertension, age 40–79 | amlodipine | β-blocker | nonfatal MI and fatal CHD | 66 | 0.90 (0.79–1.02) | Limited (4) | No: limited | No |
| Hypertension | INSIGHT | High-risk hypertension, age ≥55 | nifedipine | thiazide | CV death, MI, HF or stroke | 42 | 1.10 (0.91–1.34) [RR] | Good (2) | Yes | No |
| ACS / MI | PLATO | ACS within 30 d | ticagrelor | clopidogrel | vascular death, MI or stroke | 12 | 0.84 (0.77–0.92) | Good (2) | Yes | No |
| ACS / MI | VALIANT | MI within 30 d | ARB | ACEi | all-cause death | 25 | 1.00 (0.90–1.11) [97.5% CI] | Good (2) | Yes | Yes |
| Diabetes | EMPA-REG OUTCOME | T2D with established CVD | SGLT2i | DPP-4i (placebo proxy) | 3-point MACE | 37 | 0.86 (0.74–0.99) [95.02% CI] | Moderate (3) | Yes | No |
| Diabetes | CAROLINA | T2D | linagliptin | glimepiride | 3-point MACE | 76 | 0.98 (0.84–1.14) [95.47% CI] | Good (2) | Yes | No |
| Diabetes | LEADER | T2D with CVD, age ≥50 | liraglutide | DPP-4i (placebo proxy) | CV death, nonfatal MI or nonfatal stroke | 46 | 0.87 (0.78–0.97) | Moderate (3) | Yes | No |
| Diabetes | SUSTAIN-6 | T2D with CVD, age ≥50 | semaglutide | DPP-4i (placebo proxy) | CV death, nonfatal MI or nonfatal stroke | 25 | 0.74 (0.58–0.95) | Moderate (3) | Yes | No |
| Diabetes | REWIND | T2D, age ≥50 | dulaglutide | DPP-4i (placebo proxy) | nonfatal MI, nonfatal stroke or CV death (incl. unknown causes) | 65 | 0.88 (0.79–0.99) | Limited (4) | No: limited | No |
| Diabetes | DECLARE-TIMI 58 | T2D, age ≥40 | dapagliflozin | DPP-4i (placebo proxy) | CV death or HF hospitalization | 50 | 0.83 (0.73–0.95) | Limited (4) | No: limited | No |
| Diabetes | CANVAS Program | T2D, age ≥30 | canagliflozin | DPP-4i (placebo proxy) | CV death, nonfatal MI or nonfatal stroke | 43 | 0.86 (0.75–0.97) | Moderate (3) | Yes | No |
| Diabetes | TECOS | T2D with CVD, age ≥50 | sitagliptin | sulfonylurea (placebo proxy) | CV death, nonfatal MI, nonfatal stroke or UA hospitalization | 36 | 0.98 (0.88–1.09) | Moderate (3) | Yes | No |
| Diabetes | CARMELINA | T2D with kidney disease | linagliptin | sulfonylurea (placebo proxy) | CV death, nonfatal MI or nonfatal stroke | 26 | 1.02 (0.89–1.17) | Moderate (3) | Yes | No |
| Other | ONTARGET | Established vascular disease or high-risk diabetes, age ≥55 | ARB | ACEi | CV death, MI, stroke or HF hospitalization | 56 | 1.01 (0.94–1.09) [RR] | Limited (4) | No: limited | No |
| Other | PRECISION | Arthritis with CV risk | celecoxib | naproxen | CV death (incl. hemorrhagic), nonfatal MI or nonfatal stroke (APTC) | 34 | 0.93 (0.76–1.13) | Good (2) | Yes | No |
| Other | AMPLIFY | Acute VTE | apixaban | warfarin | recurrent symptomatic VTE or VTE-related death | 6 | 0.84 (0.60–1.18) [RR] | Moderate (2) | Yes | No |
| Other | LODESTAR | Coronary artery disease | rosuvastatin | atorvastatin | 3-y death, MI, stroke or any coronary revascularization | 36 | 1.06 (0.86–1.30) | Moderate (2) | Yes | No |
| Other | PROVE IT-TIMI 22 | ACS within 30 d | atorvastatin | pravastatin | death, MI, UA rehospitalization, revascularization ≥30 d or stroke | 24 | 0.84 (0.74–0.95) | Moderate (3) | Yes | No |

For each trial, we specified the target trial protocol and its emulation following the TARGET guideline, summarized using the population, intervention, comparator, outcome and time (PICOT) elements (Table 1; eMethods 4).^21^ Each emulation used a new-user, active-comparator design and estimated the effect of treatment initiation, analogous to the intention-to-treat effect.

### AI-ECG and AI-EHR learned representations

*AI-ECG*. We used the most recent 12-lead ECG within 365 days before or on the index date. ECGs were encoded with an AI-ECG signal model adapted from an image-based biometric contrastive learning (BCL) model, a self-supervised approach that learns patient-specific representations of cardiac structure and function without diagnostic labels.^13^ The model produced a 256-dimensional embedding per ECG, which was reduced to 32 principal components within each trial (eMethods 5).

*AI-EHR*. We used CLMBR-T, a transformer foundation model pretrained on the coded EHR data of 2.57 million patients.^15^ Applied without fine-tuning to each patient’s coded history of diagnoses, drug orders, procedures, test orders and visits before the index date, it reads codes but not measured values. Its output was reduced to 64 principal components within each trial (eMethods 5).

As placebos, each representation was permuted between patients within each trial (permuted AI-ECG and permuted AI-EHR), which preserves its dimension but removes its information about the patient.

### Propensity score specifications

Within each trial, we estimated the PS by L2-penalized (ridge) logistic regression on standardized covariates (eMethods 6). We compared a ladder of PS specifications of increasing richness and added each representation to every level, to identify where each representation adds the most. PS-Demo included age, sex and calendar year of index. PS-CVD5, the primary specification, added hypertension, type 2 diabetes, coronary artery disease, atrial fibrillation (AF) and heart failure. PS-CVD10 added chronic kidney disease, chronic obstructive pulmonary disease or asthma, peripheral artery disease, stroke or transient ischemic attack, and valvular heart disease. The clinical PS (PS-Clinical) further included measured vital signs and laboratory values, medication orders and healthcare use, with missing values handled by multiple imputation (5 draws). The high-dimensional PS (hdPS) added 200 empirically selected yes/no code features to demographics and 9 to 13 investigator-selected diagnoses.^14^

Each specification was fitted alone and with AI-ECG, AI-EHR, both, or a permuted placebo, so that PS-Demo with the representations contained no investigator-chosen diagnoses, laboratory values or codes. Patients were matched 1:1 without replacement by nearest-neighbor matching on the PS logit with a caliper of 0.2 standard deviations of the logit.

### Covariate balance

The primary outcome was balance, after matching, on characteristics not included in the PS under evaluation, summarized as the absolute standardized mean difference (|SMD|).^22^ The primary panel comprised 54 non-coded characteristics: vital signs and core laboratory values including observed left ventricular ejection fraction (LVEF) (9), other laboratory values including N-terminal pro–B-type natriuretic peptide (NT-proBNP) and estimated glomerular filtration rate (eGFR) (10), and 35 echocardiographic measures of left ventricular (LV) structure, LV function, diastolic function and left atrial size, right ventricular (RV) and pulmonary measures, and valves and aorta (eTable 2). No echocardiographic measure was a PS input. A secondary panel added 4 coded-record summaries (medications, healthcare use, held-out codes and a prognostic score). An expanded panel of a median of 329 mostly code-based characteristics per trial was assessed descriptively (eFigure 2).

**Figure 2.**
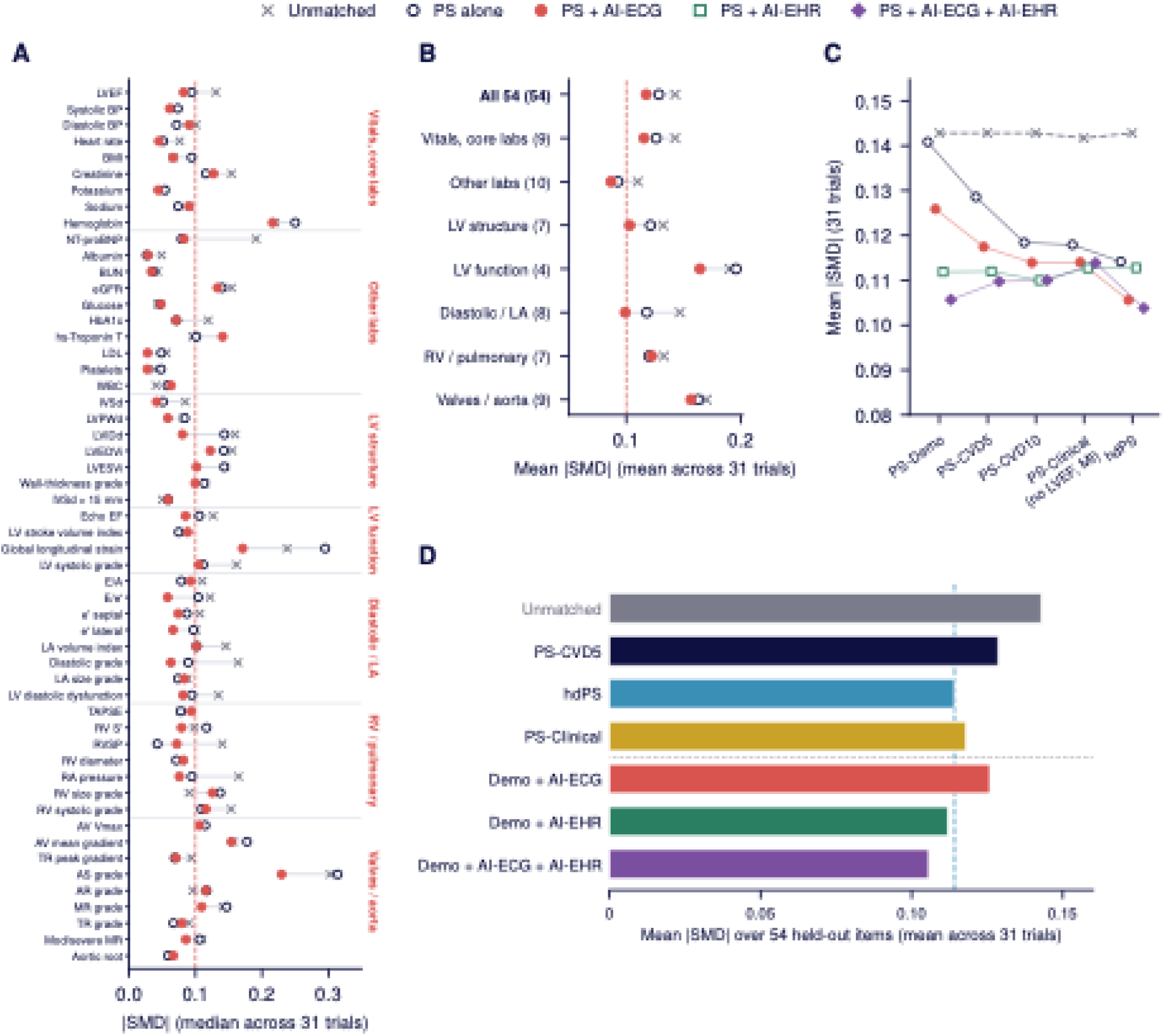
Held-out covariate balance. **A.** Absolute standardized mean difference (|SMD|) for each of the 54 held-out characteristics (median across trials), unmatched and after matching with PS-CVD5 alone or with AI-ECG. **B.** Mean |SMD| by domain for the same arms. **C.** Mean |SMD| across the PS ladder (PS-Demo, PS-CVD5, PS-CVD10, PS-Clinical and hdPS), unmatched and with PS alone, PS + AI-ECG, PS + AI-EHR and PS + AI-ECG + AI-EHR; labels give the relative change with AI-ECG. **D.** Overall balance (mean |SMD| over the 54 held-out characteristics) with the conventional PS specifications (PS-CVD5, hdPS and PS-Clinical) and with demographics plus AI-ECG, AI-EHR or both.

Balance was compared in two analyses. First, to evaluate the added value of each representation to conventional adjustment, each representation was added to every level of the PS ladder and compared with the same PS without it, with PS-CVD5 as the primary comparison. Second, to compare the AI representations with conventional adjustment, PS models of demographics and the representations alone were compared with the conventional PS specifications, with the hdPS, which uses all the coded information available, as the main reference.

### Trial emulation analysis

Emulated hazard ratios (HRs) were estimated with Cox proportional hazards models in the matched cohort with robust variance clustered on matched pairs. Agreement with each RCT was assessed as the Pearson correlation of emulated and RCT log HRs across trials; estimate agreement, defined as an emulated HR within the RCT 95% CI; standardized difference agreement, defined as a difference between emulated and RCT log HRs within 1.96 times its combined standard error; and the absolute difference between emulated and RCT log HRs (|Δ log HR|).^5,23^ Agreement was assessed for each PS specification with and without each representation, and by emulation quality as a sensitivity analysis.

### External validation

We validated the pipeline in two further data sources, MIMIC-IV and CHS, and used SPRINT to test whether AI-ECG could recover information about a withheld biomarker. Because few trials could be emulated in each source, external emulations were selected with the feasibility criteria only.

MIMIC-IV records inpatient, intensive care and emergency department care. Thus, we emulated trials whose treatment starts in hospital: 7 cardiovascular trials (PLATO, ARISTOTLE, ROCKET AF, TRANSFORM-HF, COMET, SOAP II and ELITE II) that met the feasibility criteria, and a negative-control trial (PEPTIC) (eMethods 2). Each was a new-user, active-comparator design with time zero at the first inpatient order of either study drug, and follow-up was limited to 12 months or less because deaths are recorded for about a year after discharge. The PS-CVD5 analog included demographics and the 5 diagnoses coded in earlier admissions. AI-ECG and AI-EHR used the same models as in YNHHS, with AI-EHR reading each patient’s history before the index admission, and the hdPS was rebuilt on the same window so that it saw the same coded history. The held-out panel comprised 26 laboratory, vital sign, ventilation and utilization characteristics, with utilization excluded for the hdPS and AI-EHR.

CHS is a population-based cohort of adults aged 65 years or older, enrolled in 1989–1990 and 1992–1993, with annual examinations through 1999 that recorded medications by drug class and included ECGs. Treatment initiation was emulated at these examinations, with every covariate, held-out characteristic and the ECG taken from the preceding examination. Five emulations of antihypertensive, statin and aspirin initiation met the feasibility criteria, and AI-EHR was derived from the coded CHS events, medications and hospital diagnoses (eMethods 7).

In SPRINT,^20^ we created confounding of known size within a randomized trial. All participants retained their randomized assignment to intensive or standard blood pressure treatment. From the 8,815 participants with a baseline ECG, we repeatedly selected samples in which the odds of receiving intensive treatment increased with the level of one baseline biomarker. Participants in the intensive arm with higher levels of the biomarker, and participants in the standard arm with lower levels, were more likely to be selected, as if clinicians had chosen treatment based on the biomarker. For each sample, we fitted the base propensity score, then added either AI-ECG or the biomarker itself to assess removal of confounding. We compared the resulting treatment-effect estimates on the log hazard ratio scale. The percentage of the biomarker adjustment recovered by AI-ECG was the ratio of two changes, both measured relative to the base estimate and summed across samples (eMethods 8). Hazard ratios were estimated for the SPRINT primary outcome, a composite of myocardial infarction, other acute coronary syndrome, stroke, acute decompensated heart failure or death from cardiovascular causes.

### Statistical analysis

Trials were the unit of analysis. For each trial, balance was summarized as the mean |SMD| over the characteristics observed in both compared arms and as the proportion of characteristics with an |SMD| <0.1. The primary measure was the relative reduction in mean |SMD|, 1 minus the ratio of the across-trial means with and without the added representation, with 95% CIs from 4,000 bootstrap resamples of trials with a fixed seed. Paired differences were tested with exact sign-flip permutation tests across trials, one-sided for a representation against its base or its placebo and two-sided for comparisons between PS specifications and for placebos against base. Robustness was assessed by clustering trials that shared a comparator and by leave-one-trial-out analysis. The false discovery rate was controlled by the Benjamini–Hochberg method within the balance and agreement families; domain-level results were exploratory. Trials were also grouped descriptively by type of treatment decision, as cardiac-physiology decisions (rhythm control, and heart-failure and renin–angiotensin drug choice) or other decisions, without tests of group differences.

Sensitivity analyses used alternative matching and weighting (a caliper of 0.1, 1:3 matching, inverse probability of treatment weighting, overlap weighting and a gradient-boosted PS with 5-fold cross-fitting), all 37 feasible trials and other trial sets, an alternative emulation-quality framework, corrected cohort specifications, AI-EHR with 32 components, exclusion of index-day ECGs, a cross-validated PS penalty, a PS of yes/no flags for every recorded diagnosis, balance among patients matched under both compared PS models and exclusion of characteristics recorded in fewer than 50 patients in either treatment group (eMethods 9). This study was exploratory, and all analyses are reported. Analyses were performed in Python 3.11 (eMethods 10).

## RESULTS

In LATENT-RCT, we extracted structured variables and two learned representations, an AI-EHR embedding of the coded record and an AI-ECG embedding of the 12-lead ECG. Each representation was added to a ladder of five conventional PS specifications, from demographics alone (PS-Demo) to the hdPS, and patients were matched on the PS. We then assessed balance on held-out characteristics and agreement of the emulated hazard ratios with the results of 31 landmark cardiovascular RCTs (**Figure 1**).

### Trial and study population

The 31 analyzed trials covered AF (11), diabetes (7), heart failure (5), hypertension (2), acute coronary syndromes or myocardial infarction (2) and other indications (4) (**Table 1**). Across the 31 health-system emulations, there were 211,054 patient–trial records with both an ECG and an AI-EHR representation (median, 5,080 per trial; range, 1,546–22,277). With PS-CVD5, 43,644 matched pairs were formed (median, 1,062 per trial; range, 397–4,100), and on average 88.2% of the smaller treatment group was matched, compared with 87.2% with AI-ECG, 80.2% with AI-EHR and 78.8% with both. In the external data sources, the analyses included 37,694 patient–index records in the 7 MIMIC-IV cardiovascular trials, 316 to 1,139 matched pairs with the PS-CVD5 analog in each of the 5 CHS emulations and 8,815 SPRINT participants with a baseline ECG.

### AI-ECG captures cardiac physiology missing from structured covariates

We first added each representation to PS-CVD5, the primary specification, and measured balance after matching on the 54 held-out vital sign, laboratory and echocardiographic characteristics. Adding AI-ECG reduced held-out imbalance by 8.7% (95% CI, 4.2%–13.5%; 20 of 31 trials; q = .004), whereas the permuted AI-ECG did not (0.4%; 95% CI, −3.5% to 4.3%) (**Figure 2A**). The reduction was largest in the echocardiographic domains, which no PS included: 16.1% for LV function (95% CI, 2.5%–28.6%), 16.0% for diastolic function and left atrial size (95% CI, 5.5%–24.7%) and 15.0% for LV structure (95% CI, 3.5%–25.3%), compared with 8.5% for vital signs and core laboratory values and 6.5% for other laboratory values (**Figure 2B**). Among individual characteristics, the largest reductions were in global longitudinal strain (median |SMD|, 0.30 to 0.17), aortic stenosis grade (0.31 to 0.23) and LV end-diastolic diameter (0.14 to 0.08). Echocardiographic characteristics were recorded for a median of 18% to 31% of matched patients, depending on the domain, and global longitudinal strain for 1.4% (median, 19 treated and 13 control patients per trial). The gains were concentrated in trials whose treatment choice depends on cardiac physiology, such as rhythm control and heart-failure drug choice (eFigure 3). Results for each characteristic, with the number of matched patients with a value in each treatment group, are given in eTable 3.

**Figure 3.**
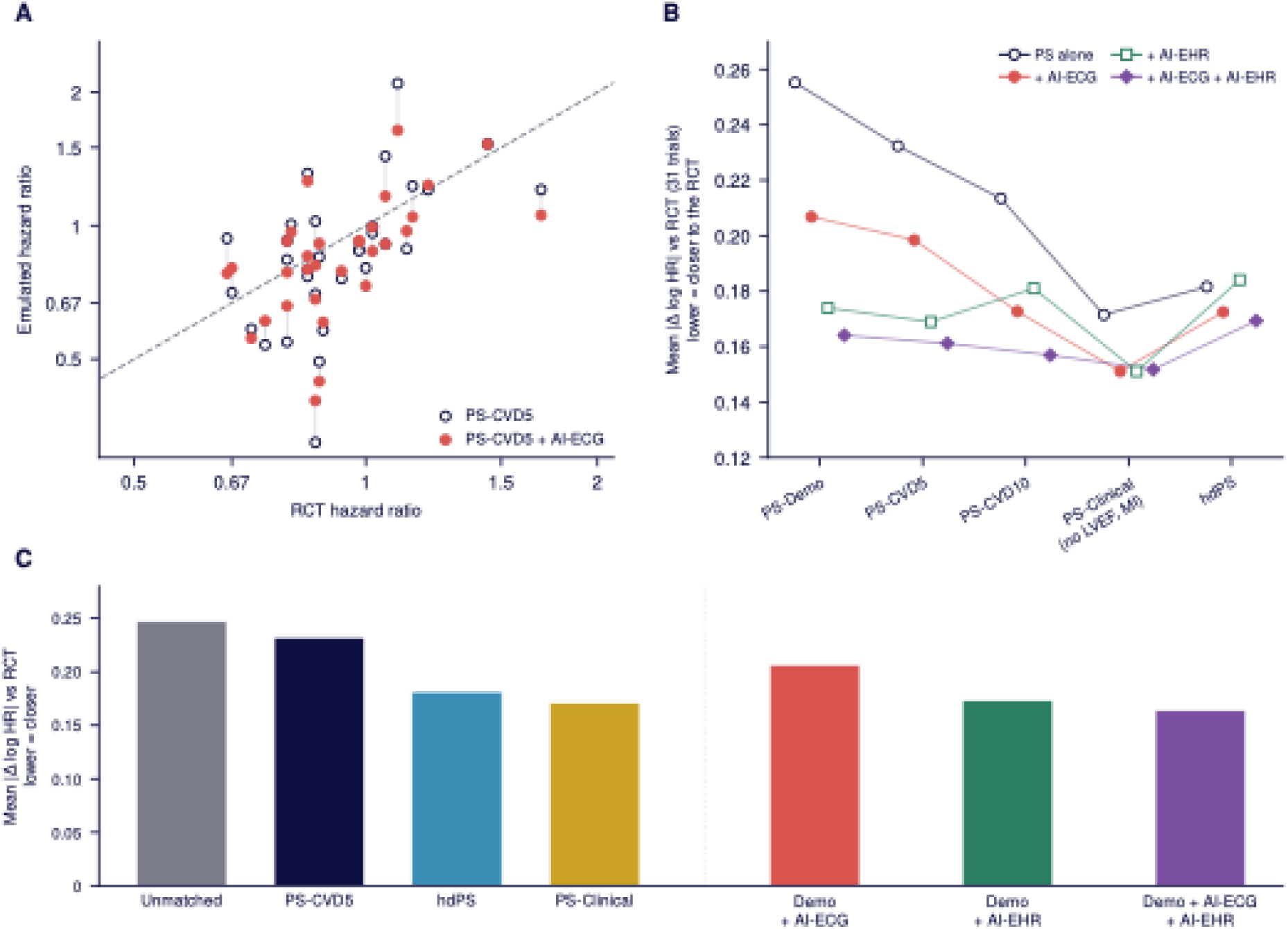
Agreement of emulated and RCT results. **A.** Emulated vs RCT hazard ratios with PS-CVD5 alone and with AI-ECG. **B.** Mean absolute difference between emulated and RCT log hazard ratios (|Δ log HR|) across the PS ladder. **C.** Mean |Δ log HR| with the conventional PS specifications (PS-CVD5, hdPS and PS-Clinical) compared with demographics plus AI-ECG, AI-EHR or both with the differences from PS-CVD5 and from the hdPS.

### The representations across the propensity score ladder

The added value of each representation was largest with the sparsest PS and diminished as conventional covariates became richer (**Figure 2C**). AI-ECG reduced imbalance at every level of the ladder, by 10.6% with PS-Demo, 8.7% with PS-CVD5, 3.8% with PS-CVD10, 3.3% with PS-Clinical and 7.1% with the hdPS. AI-EHR, which reads the same coded record from which conventional covariates are built, reduced imbalance by 20.6% with PS-Demo and 12.9% with PS-CVD5 but added nothing to the hdPS (0.6%), whereas AI-ECG still improved balance with the hdPS (P = .015). Together, the two representations reduced imbalance by 25.4% with PS-Demo, 14.6% with PS-CVD5 and 8.5% with the hdPS.

### AI representations compared with traditional PS matching

We next compared PS models built from demographics and the representations alone, without investigator-selected clinical covariates, with conventional PS models, taking the hdPS, which uses all the coded information available, as the reference (**Figure 2D**). With a single representation, demographics and AI-ECG balanced the held-out characteristics less well than the hdPS (10.2% higher imbalance; P = .029), and demographics and AI-EHR did not differ significantly from it (2.0% lower; P = .53). With both representations, imbalance was 8.0% lower than with the hdPS (95% CI, 1.9%–13.6%; 25 of 31 trials; P = .012). The combination was also better balanced than PS-CVD5 (17.8% lower; 95% CI, 11.8%–23.6%; P < .001) and PS-Clinical (7.0% lower; 95% CI, 1.1%–12.7%; P = .033).

### Agreement with RCT results

Adding the representations brought emulated hazard ratios closer to RCT results (Figure 3; eTable 4). With PS-CVD5, the mean |Δ log HR| fell by 15% with AI-ECG (0.232 to 0.198; 20 of 31 trials closer; P = .035) (**Figure 3A**), by 27% with AI-EHR (0.169; P = .025) and by 31% with both (0.161; P = .018), and the representations reduced it at every level of the PS ladder except AI-EHR with the hdPS (**Figure 3B**). Demographics and both representations gave a mean |Δ log HR| of 0.164, 29% lower than with PS-CVD5 (P = .037) and lower than with the hdPS (0.182) and PS-Clinical (0.171) (**Figure 3C**). Standardized difference agreement increased from 74% of trials with PS-CVD5 to 84% with demographics and both representations, approaching the 87% of PS-Clinical. To test whether this improvement was specific to the corresponding trial, we randomly reassigned the published RCT estimates across emulations 20,000 times. For PS-CVD5 with both representations, the reduction in average discrepancy was no greater than under random reassignment (P = .97). Per-trial estimates are shown in eFigure 4. Agreement improved most in excellent or good emulations (eFigure 5).

**Figure 4.**
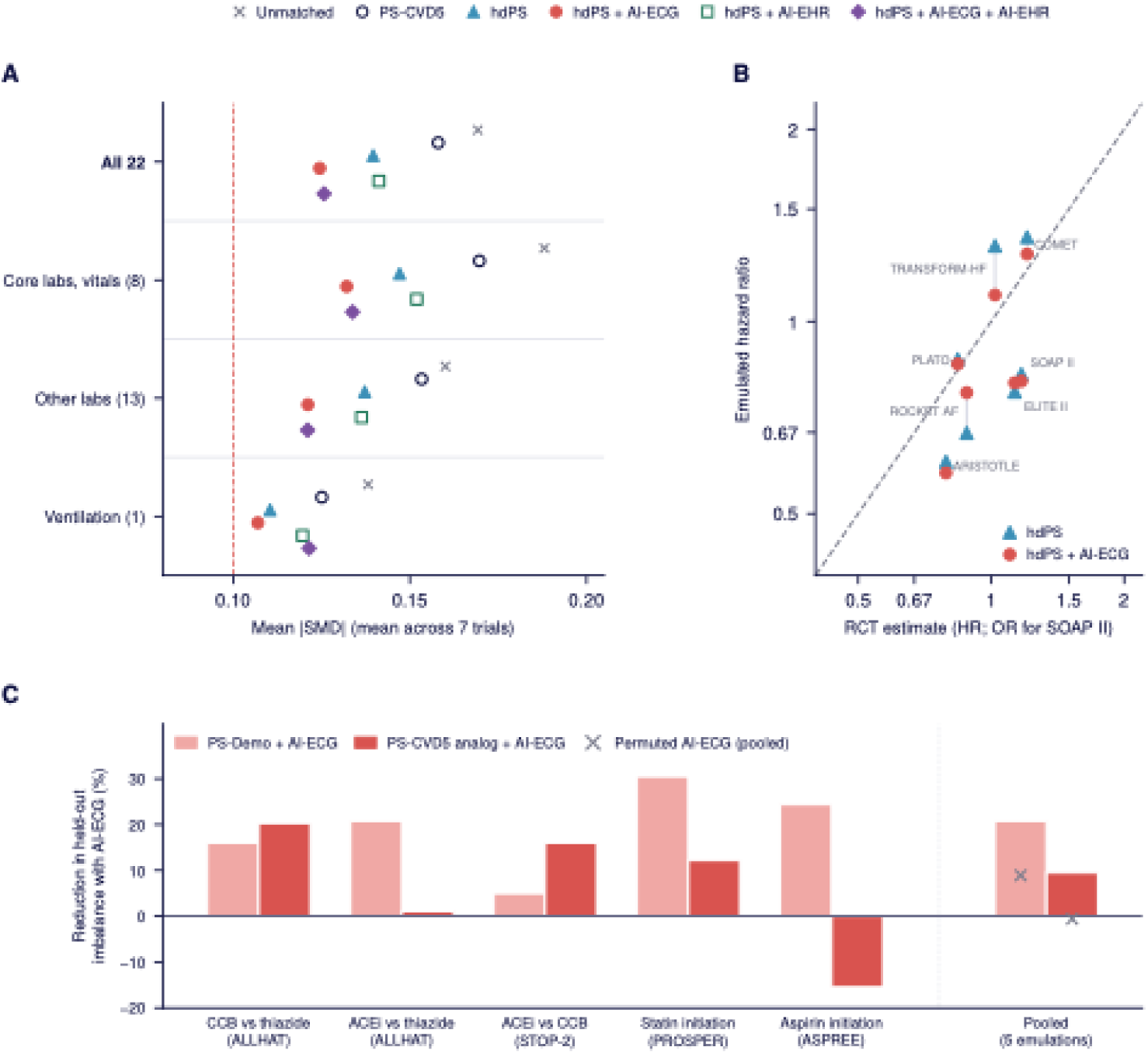
External validation. **A.** MIMIC-IV (7 trials): mean |SMD| over the 22 held-out characteristics (all) and by domain (core laboratory values and vital signs, other laboratory values and ventilation), unmatched and after matching with the PS-CVD5 analog, the hdPS built on the same pre-admission record as AI-EHR, and the hdPS with AI-ECG, AI-EHR or both. **B.** MIMIC-IV: emulated vs RCT hazard ratios for the 7 trials with the hdPS alone and with AI-ECG (the SOAP II benchmark is an odds ratio). **C.** Cardiovascular Health Study (5 emulations): relative reduction in mean |SMD| over the held-out echocardiographic, laboratory, vital sign and functional characteristics when AI-ECG was added to PS-Demo or to the PS-CVD5 analog, for each emulation (calcium-channel blocker [CCB] vs thiazide, angiotensin-converting enzyme inhibitor [ACEi] vs thiazide, ACEi vs CCB, statin initiation and aspirin initiation, with the benchmark trial in parentheses) and pooled across emulations.

**Figure 5.**
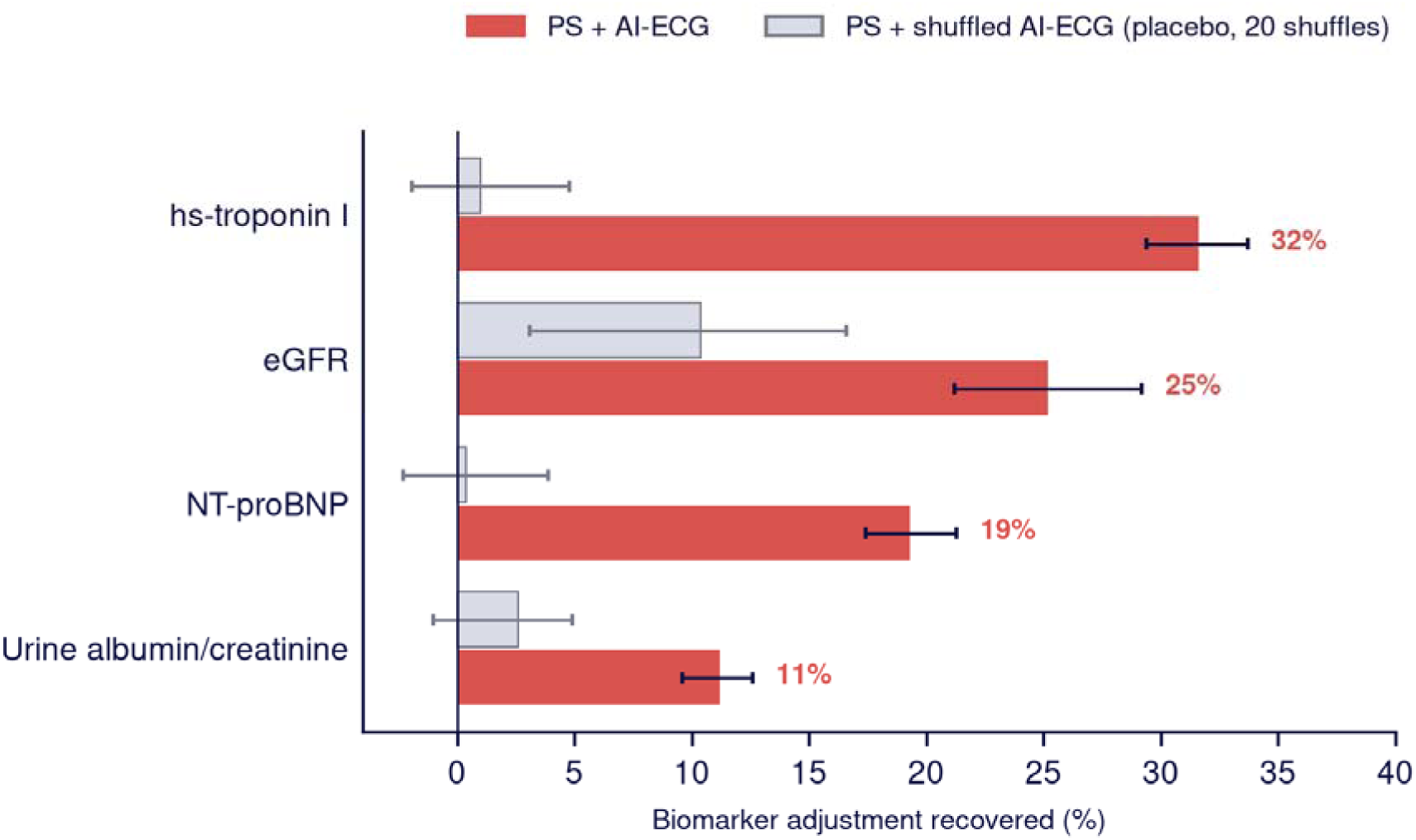
Hidden-confounder benchmark in SPRINT. Participants retained their randomized SPRINT treatment assignment. Across 300 samples drawn from 8,815 participants with a baseline ECG, selection depended on treatment arm and one baseline biomarker at a time. In the moderate scenario, the odds of intensive treatment in the selected sample tripled per SD increase in the biomarker. Bars show the percentage of the difference between the base and biomarker-adjusted log hazard ratios recovered by adding AI-ECG or a permuted ECG representation (placebo; mean of 20 independent shuffles) for high-sensitivity troponin I, eGFR, NT-proBNP and the urine albumin-to-creatinine ratio. The 95% CIs for AI-ECG are based on bootstrap resampling of draws. Whiskers on the placebo bars show the 2.5th to 97.5th percentiles across the 20 shuffles, as in eTable 8B. A value of 100% means that the ECG recovered the full change obtained by adjusting for the biomarker directly. The four biomarkers shown met a post hoc criterion requiring the magnitude of bias with the base score to exceed twice that with direct biomarker adjustment. Results for all 21 scenarios appear in eTable 8.

### Sensitivity analyses

The balance gains with PS-CVD5 were consistent with a caliper of 0.1 (AI-ECG, 7.6%; AI-EHR, 11.1%; both, 16.1%), 1:3 matching (6.2%, 14.1% and 13.6%) and overlap weighting (7.5%, 14.1% and 16.7%; all patients retained), and the AI-ECG gain persisted with inverse probability of treatment weighting (5.1%), with index-day ECGs excluded (7.8%), with corrected cohort specifications (7.0%) and on a 58-item secondary panel that added 4 coded-record summaries (8.6%) (eTable 5). The reductions were similar among the smaller-group patients matched both with and without the representations, each keeping their own matched partner (AI-ECG, 7.4%; AI-EHR, 10.9%; both, 14.1%), whereas restricting the PS-CVD5 sample to these patients did not itself improve balance (imbalance 1.1% to 2.2% higher). Excluding characteristics recorded in fewer than 50 patients in either treatment group of a trial increased the reductions (10.0%, 16.8% and 19.5%) (eTable 5E).

### External validation

In MIMIC-IV (7 cardiovascular trials; 37,694 patient–index records), the representations improved balance on 22 held-out laboratory, vital sign and ventilation characteristics (Figure 4A; eTable 6). Taking the hdPS built from the same pre-admission record as the reference, the PS-CVD5 analog was 13.2% less well balanced (P = .016). Adding AI-ECG to the hdPS reduced imbalance by a further 10.8% (7 of 7 trials; P = .008) and adding both representations by 10.0% (P = .016), whereas adding AI-EHR alone did not change it (1.2% higher; P = .62). With AI-ECG, the mean |Δ log HR| fell from 0.239 with the hdPS to 0.187, with 5 of 7 trials closer to the RCT result (**Figure 4B**). In PEPTIC, the negative-control trial (RCT relative risk, 1.05), adding AI-ECG moved the hazard ratio toward the RCT result with every PS (with the hdPS, from 1.20 to 1.15), and adding both representations to the PS-CVD5 analog moved it from 1.51 to 1.21 (eTable 6). In 5 CHS emulations (**Figure 4C**), AI-ECG predicted the held-out characteristics beyond hospital diagnosis, procedure and medication codes in cross-validated analyses, whereas AI-EHR did not. Adding AI-ECG reduced held-out imbalance by 20.8% with demographics alone, with reductions in all 5 emulations, and by 9.5% with the PS-CVD5 analog, with the largest reductions in echocardiographic measures (mean |SMD|, 0.081 to 0.058). The 9.5% reduction with the PS-CVD5 analog fell within the range observed with randomly permuted ECG representations. AI-ECG also brought emulated hazard ratios closer to RCT results (mean |Δ log HR|, 0.157 to 0.122), whereas AI-EHR did not improve balance beyond the code-based PS (0.4% higher).

### Hidden-confounder benchmark in SPRINT

In the SPRINT samples with moderate confounding (odds ratio of 3 for intensive treatment per SD higher biomarker level), AI-ECG recovered 31.6% (95% CI, 29.4%–33.7%) of the change in the estimated treatment effect achieved by adjusting directly for high-sensitivity troponin I, 25.2% (95% CI, 21.2%– 29.2%) for eGFR, 19.3% (95% CI, 17.4%–21.3%) for NT-proBNP and 11.2% (95% CI, 9.6%–12.6%) for the urine albumin-to-creatinine ratio. Across the four biomarkers, AI-ECG recovered 8.6 to 30.6 percentage points more of the biomarker adjustment than did the mean of 20 randomly permuted ECG representations (eTable 8B). Across milder and stronger confounding scenarios, the proportion recovered ranged from 7.4% to 34.1% (eFigure 6). Of the 8,815 baseline ECGs, 229 (2.6%) were recorded after randomization. When the analysis was restricted to the 8,586 participants whose ECG was recorded on or before the day of randomization, AI-ECG recovered 28.0% (95% CI, 25.9%–30.1%) of the troponin I adjustment, and 7.0 to 27.6 percentage points more of the biomarker adjustment than the permuted placebo across the four biomarkers (eTable 8D). In the troponin I scenario, AI-ECG reduced bias relative to the reweighted randomized estimate by 24.8%, compared with 78.5% for direct troponin adjustment (eTable 8). AI-ECG reduced the imbalance in Cornell voltage, the positive control, by 55% and left LDL cholesterol, the negative control, unchanged (eTable 8). With the secondary outcome, a composite of the SPRINT primary outcome or death from any cause, the results were similar (10.5% to 30.2% at odds ratio 3), and AI-ECG recovered 25.2% (95% CI, 18.5%–31.6%) of the change in the estimated treatment effect obtained by adjusting for Cornell voltage (eTable 8).

## DISCUSSION

In LATENT-RCT, foundation-model representations of the ECG and of the EHR improved confounding control in emulations of 31 cardiovascular RCTs. Adding AI-ECG to a PS of demographics and five cardiovascular diagnoses improved balance on held-out characteristics, with the largest gains in echocardiographic measures of LV structure, LV function and diastolic function that no PS included. The added value of AI-ECG was largest when the PS was sparse and persisted with a high-dimensional PS. A PS of demographics and AI-EHR balanced held-out characteristics as well as a high-dimensional PS, and a PS of demographics and both representations, built without investigator-selected clinical covariates, balanced them better than PS-CVD5, a high-dimensional PS and a clinical PS with measured vital signs and laboratory values. The representations also brought emulated hazard ratios closer to RCT results, and the balance gains were reproduced in a second health system and, directionally, in an epidemiological cohort. In SPRINT samples selected to create biomarker imbalance, AI-ECG recovered part of the adjustment achieved by including the cardiac or renal biomarker itself.

These findings extend efforts to strengthen confounding control in target trial emulation beyond investigator-chosen covariates. Benchmarking initiatives have shown that carefully designed emulations can reproduce many trial results,^4,5^ and data-driven approaches such as the hdPS and large-scale PS models broaden adjustment to hundreds or thousands of coded features.^14,24^ These approaches, however, remain limited to what is coded. For cardiovascular trials, cardiac physiology is an important example of this gap: ventricular function, chamber size, atrial substrate and congestion drive both the choice of therapy and prognosis, yet they are rarely measured systematically at treatment initiation in routine care and are absent from conventional PS models. Complementary data sources can help close such gaps; in FinnGen, for example, polygenic scores were used to diagnose residual imbalance in target trial emulations and to inform trial design.^25^ Unstructured signals such as the ECG, together with learned representations of the full coded record, could similarly extend target trial emulation to new data sources and use cases. To our knowledge, this is the first study to evaluate foundation-model representations of the ECG and of the EHR for confounding control across a large set of benchmarked trial emulations, and it shows that both capture information that conventional PS models miss.

The two representations contributed different information. AI-ECG improved balance most in echocardiographic measures and in trials whose treatment decisions depend on cardiac physiology, such as rhythm control and heart-failure drug choice, and it still improved balance when added to a high-dimensional PS, both in YNHHS and in MIMIC-IV, and in CHS it predicted held-out characteristics beyond the coded record. This is consistent with the ECG recording physiology that the coded record does not contain. AI-EHR, by contrast, improved balance mostly in laboratory values and vital signs and added little to a high-dimensional PS built from the same codes, which suggests that it condenses the information that hdPS algorithms extract from the coded record into a single compact representation. Combined, the two representations outperformed either alone and each conventional specification, consistent with two complementary sources of information: the coded history of a patient’s care and the physiology recorded on the ECG.

These findings have practical implications for generating evidence from routine care. Target trial emulations require each covariate to be specified, extracted, coded and validated for every study, a labor-intensive process whose definitions differ across health systems. A pretrained representation condenses this information into a fixed set of numbers that can be computed from data already collected in routine care, and the same models were applied without modification in a second health system. The ECG is inexpensive, acquired routinely and available for most patients with cardiovascular disease, so an ECG representation can supply physiological information where echocardiography and laboratory measurements are missing. Together, these properties could make target trial emulations faster to conduct and easier to reproduce across health systems, supporting site-specific evidence for populations that are underrepresented in RCTs, while careful alignment of eligibility, treatment strategies, time zero and outcomes with the target trial remains essential.

Several limitations warrant consideration. This was an exploratory study, and these findings require confirmation under prospectively specified analyses. Better balance on observed characteristics does not establish exchangeability, particularly when those characteristics are measured selectively, and several held-out characteristics have coded proxies that AI-EHR and the hdPS can use. PS models with AI-EHR matched a smaller share of the smaller treatment group, so balance was assessed in somewhat different populations, and the gains were weaker with inverse probability of treatment weighting. The improvement in agreement with RCT results was not specific to individual trials when RCT results were reassigned across trials, and RCT estimates are imperfect benchmarks when populations, treatment implementation, follow-up or outcomes differ. Requiring an available ECG restricts the population to which these findings apply, and ECGs recorded on the index day leave uncertainty about their timing relative to treatment, although the gains persisted when they were excluded. Finally, the external validation included few trials, selected with the feasibility criteria only, the grouping of trials by cardiac-physiology decision was descriptive, the balance gain in CHS with the PS-CVD5 analog was within the range of permuted placebos, and the benchmark within SPRINT used a single trial. As in all target trial emulations, confounding by indication, the clinical reasons for prescribing one treatment rather than the other, cannot be fully separated from the comparison of the treatments themselves, even with richer adjustment.

## Conclusion

In conclusion, foundation-model representations of the ECG and the EHR improved held-out covariate balance in target trial emulations of cardiovascular RCTs and, together, matched or exceeded investigator-built PS specifications without study-specific feature engineering. The EHR representation condensed the information contained in the coded record, and the ECG added physiological information that the record lacks. These representations offer a reusable and scalable foundation for confounding control in trial emulations across health systems, particularly where measured physiology is sparse.

## Data Availability

All data produced in the present work are contained in the manuscript

## ACKNOWLEDGMENTS

RC was a research fellow supported by the Sarnoff Cardiovascular Research Foundation.

## REFERENCES

1. Bothwell, L. E., Greene, J. A., Podolsky, S. H. & Jones, D. S. Assessing the Gold Standard — Lessons from the History of RCTs. N. Engl. J. Med. 374, 2175–2181 (2016).

2. Sherman, R. E. et al. Real-World Evidence — What Is It and What Can It Tell Us? N. Engl. J. Med. 375, 2293–2297 (2016).

3. Hernán, M. A. & Robins, J. M. Using Big Data to Emulate a Target Trial When a Randomized Trial Is Not Available. Am. J. Epidemiol. 183, 758–764 (2016).

4. Franklin, J. M. et al. Emulating Randomized Clinical Trials With Nonrandomized Real-World Evidence Studies. Circulation 143, 1002–1013 (2021).

5. Wang, S. V. et al. Emulation of Randomized Clinical Trials With Nonrandomized Database Analyses: Results of 32 Clinical Trials. JAMA 329, 1376 (2023).

6. Schneeweiss, S., Desai, R. J. & Ball, R. A future of data-rich pharmacoepidemiology studies: transitioning to large-scale linked electronic health record + claims data. Am. J. Epidemiol. 194, 315–321 (2025).

7. Gombar, S., Callahan, A., Califf, R., Harrington, R. & Shah, N. H. It is time to learn from patients like mine. Npj Digit. Med. 2, 16 (2019).

8. Haneuse, S., Arterburn, D. & Daniels, M. J. Assessing Missing Data Assumptions in EHR-Based Studies: A Complex and Underappreciated Task. *JAMA Netw*. Open 4, e210184 (2021).

9. Choi, R. B. & Khera, R. Artificial intelligence and the evolution of the electrocardiogram: from cardiovascular diagnostic tool to digital biomarker. Eur. Heart J. - Digit. Health 7, ztag091 (2026).

10. Attia, Z. I. et al. Screening for cardiac contractile dysfunction using an artificial intelligence–enabled electrocardiogram. Nat. Med. 25, 70–74 (2019).

11. Dhingra, L. S. et al. Ensemble Deep Learning Algorithm for Structural Heart Disease Screening Using Electrocardiographic Images. J. Am. Coll. Cardiol. 85, 1302–1313 (2025).

12. Dhingra, L. S. et al. Heart failure risk stratification using artificial intelligence applied to electrocardiogram images: a multinational study. Eur. Heart J. 46, 1044–1053 (2025).

13. Sangha, V. et al. Biometric contrastive learning for data-efficient deep learning from electrocardiographic images. J. Am. Med. Inform. Assoc. JAMIA 31, 855–865 (2024).

14. High-dimensional Propensity Score Adjustment in… : Epidemiology. Ovid https://www.ovid.com/jnls/epidem/fulltext/10.1097/ede.0b013e3181a663cc∼high-dimensional-propensity-score-adjustment-in-studies-of doi:10.1097/EDE.0b013e3181a663cc.

15. Guo, L. L. et al. A multi-center study on the adaptability of a shared foundation model for electronic health records. Npj Digit. Med. 7, 171 (2024).

16. Steinberg, E. et al. Language models are an effective representation learning technique for electronic health record data. J. Biomed. Inform. 113, 103637 (2021).

17. Johnson, A. E. W. et al. MIMIC-IV, a freely accessible electronic health record dataset. Sci. Data 10, 1 (2023).

18. Goldberger, A. L. et al. PhysioBank, PhysioToolkit, and PhysioNet. Circulation 101, e215–e220 (2000).

19. Fried, L. P. et al. The cardiovascular health study: Design and rationale. Ann. Epidemiol. 1, 263–276 (1991).

20. null, null. A Randomized Trial of Intensive versus Standard Blood-Pressure Control. N. Engl. J. Med. 373, 2103–2116 (2015).

21. Cashin, A. G. et al. Transparent Reporting of Observational Studies Emulating a Target Trial—The TARGET Statement. JAMA 334, 1084–1093 (2025).

22. Austin, P. C. Balance diagnostics for comparing the distribution of baseline covariates between treatment groups in propensity-score matched samples. Stat. Med. 28, 3083–3107 (2009).

23. Heyard, R., Held, L., Schneeweiss, S. & Wang, S. V. Design differences and variation in results between randomised trials and non-randomised emulations: meta-analysis of RCT-DUPLICATE data. BMJ Med. 3, e000709 (2024).

24. Tian, Y., Schuemie, M. J. & Suchard, M. A. Evaluating large-scale propensity score performance through real-world and synthetic data experiments. Int. J. Epidemiol. 47, 2005–2014 (2018).

25. German, J. et al. Incorporating genetic data improves target trial emulations and informs the use of polygenic scores in randomized controlled trial design. Nat. Genet. 57, 1620–1627 (2025).

